# Pregnancy intention, contraceptive practices and perceived barriers to family planning among pregnant women at Ho Teaching Hospital, Ghana: A cross-sectional study

**DOI:** 10.64898/2026.12.22.26371222

**Authors:** Antoinette Dzifa Lokoe, Michael Y. Amoh, Adu Appiah-Kubi, Wisdom M. Boateng, Emelda D. Wuaku, Rex M. Djokoto, Bernard K. Okai, Wisdom K. Azanu, Anthony K. Dah, Emmanuel S. K. Morhe

## Abstract

**Background:** Unintended pregnancy remains a reproductive health concern, even where awareness of contraception is high. This study assessed pregnancy intention, contraceptive practices, perceived barriers to family planning, and factors associated with reported unintended pregnancy among pregnant women receiving care at Ho Teaching Hospital, Ghana.

**Methods:** A hospital-based cross-sectional study included 350 pregnant women (response rate 95.1%) receiving care at Ho Teaching Hospital between 25 June and 12 September 2025. Data were collected through face-to-face interviews using a structured, pretested questionnaire. Pregnancy intention was assessed by a single self-reported item. Descriptive statistics, chi-square tests and crude prevalence ratios were used. The principal adjusted analysis was a post hoc, exploratory modified Poisson regression with robust standard errors; sensitivity analyses were also conducted.

**Results:** Unintended pregnancy was reported by 130 of 350 women (37.1%; 95% CI 32.2–42.3%). Self-reported contraceptive awareness was 85.7%, and 66.3% had ever used contraception. Unintended pregnancy was reported by 60.2% of single (71/118), 63.2% of divorced or separated (12/19) and 22.0% of married women (46/209). In the principal exploratory model, single women (adjusted prevalence ratio [aPR] 2.78, 95% confidence interval [CI] 2.07–3.73) and divorced or separated women (aPR 2.88, 95% CI 1.79–4.64) had a higher prevalence of reported unintended pregnancy than married women. Among never-users (n=118), fear of side effects (37.3%), cultural or religious beliefs (32.2%) and partner opposition (14.4%) were reported reasons. Long waiting times (48.0%) and judgemental provider attitudes (32.3%) were the most reported service barriers.

**Conclusion:** More than one-third of the women surveyed reported that their current pregnancy was unintended. Contraceptive awareness was high, but participants reported concerns about side effects and barriers to accessing family planning services. The findings support reviewing contraceptive counselling and service experiences in this clinical setting.

## Introduction

Unintended pregnancy generally refers to pregnancy that was mistimed or unwanted at conception. Between 2015 and 2019, an estimated 121 million unintended pregnancies occurred annually worldwide, accounting for approximately 48% of pregnancies [1]. Estimates vary substantially across settings and populations. In sub-Saharan Africa, analyses of Demographic and Health Survey data have documented differences in pregnancy intention by socioeconomic and reproductive characteristics [2, 3].

In Ghana, contraceptive awareness is widespread [4], but familiarity with a method does not necessarily mean that a woman has used it or could obtain it when needed. Previous studies have described concerns about side effects, perceptions of infertility, partner influence and problems accessing family planning services [5–8]. Pregnancy intention and reported reasons for contraceptive non-use should nevertheless be considered as separate measures: a reported concern does not, on its own, establish why an individual pregnancy occurred.

Understanding these measures among pregnant women receiving care may help identify issues to explore in contraceptive counselling and service provision. Ho Teaching Hospital is a tertiary health facility in Ghana’s Volta Region [9] and provides antenatal and family planning services. Although national surveys provide estimates of unintended pregnancy and contraceptive use in Ghana [4, 10], they are not designed to describe the contraceptive concerns and service experiences of women attending a particular facility. This study describes what women attending one tertiary hospital in the Volta Region reported about their current pregnancy, their contraceptive history and the barriers they perceived. It does not aim to estimate national or regional prevalence. Understanding these experiences within maternity care settings may inform antenatal and postpartum family planning counselling. This study assessed pregnancy intention, contraceptive awareness and use, perceived barriers to family planning, and factors associated with reported unintended pregnancy among pregnant women receiving care at Ho Teaching Hospital in Ghana’s Volta Region.

## Materials and Methods

Study design and setting. A hospital-based cross-sectional study was conducted at Ho Teaching Hospital, a tertiary referral facility in Ho, Volta Region, Ghana. The hospital provides antenatal, delivery, postnatal and family planning services. Data collection took place from 25 June to 12 September 2025.

Study population and sampling. The study included 350 pregnant women aged 15 years or older receiving pregnancy care at Ho Teaching Hospital (antenatal unit and inpatient wards). Participants were recruited by convenience sampling, approaching eligible pregnant women in the antenatal unit and inpatient wards of the hospital during the study period. Of the 350 participants, 245 (70.0%) were recruited from the antenatal unit and 105 (30.0%) from the inpatient wards according to the recruitment logs. To prevent duplicate enrolment, each participant was assigned a unique study identifier recorded on her medical folder. In total, 368 eligible women were approached and 18 declined; recruitment continued until 350 women had enrolled. Women younger than 18 years were eligible only if they gave assent and a parent or legal guardian gave written consent, in line with the procedures approved by the ethics committee; 16 participants (4.6%) were aged 15–17 years. Participants were required to be able to communicate in English or a local Ghanaian language; women who were critically ill or unable to provide informed consent were excluded. The study used Cochran’s single-proportion formula with an assumed prevalence of 29.8% [5], 95% confidence and a margin of error of 5%, giving a minimum sample size of 322 (rounded up). The achieved sample of 350 exceeded this target.

Questionnaire and data collection. A structured questionnaire developed from the literature and pretested for clarity among 20 women at a lower-level health facility (no changes were made after pretesting) was administered in face-to-face interviews. The questionnaire is provided as Supporting information (S1 File). Three nurses were trained to support data collection. Interview questions covered sociodemographic and reproductive characteristics, pregnancy planning, awareness and lifetime use of contraceptive methods, concerns about side effects, access to family planning, and partner support and decision-making. Multiple responses were permitted for questions about methods and barriers. The questionnaire was administered in English, with interpretation into Ewe or Twi for participants who did not understand English.

Outcome and exposure definitions. Pregnancy intention was assessed using the questionnaire item, “Was your current pregnancy intended/planned?” The response options were “Yes, intended” and “No”; a “No” response was classified as an unintended pregnancy, and a “Yes” response as intended. This single item does not distinguish mistimed, unwanted or ambivalent pregnancies, so some misclassification is possible and comparability with multidimensional measures is limited; the six-item London Measure of Unplanned Pregnancy was not administered. Ever-use of contraception referred to any self-reported previous method use and was distinct from use immediately before conception. Marital status was recorded at interview (single, married, divorced/separated, widowed); its timing relative to conception was not recorded. Partner support was asked of all participants (“Does your partner support use of family planning or contraceptives?”: yes, no, not sure), with no “no partner” or “not applicable” option and no reference period, so marital status does not establish whether a woman had a partner and responses reflect her perception at interview. Reasons for never-use were elicited among women who reported never having used contraception (n=118); other perceived service barriers were reported for the full sample unless indicated otherwise. Self-reported awareness was analysed as recorded. Two additional operational measures were defined post hoc: self-reported awareness or reported prior use of a specific named method, and self-reported awareness or any reported prior use. These are composite indicators rather than verified corrections to awareness. Residence was recorded as Ho or Outside Ho. Responses recorded as “Other” were retained in their original categories; the family planning decision-maker variable retained four recorded groups: joint decision, participant alone, partner alone and Other/unallocated.

Statistical analysis. Data entry, descriptive and bivariate analyses, and the initial binary logistic regression were reported using SPSS Statistics version 20. Modified Poisson regression and Firth penalised-likelihood logistic regression were conducted in Python. Continuous variables were summarised as means and standard deviations and categorical variables as frequencies and percentages. Pearson chi-square tests were used to examine bivariate associations with pregnancy intention; Monte Carlo permutation testing was reported for sparse cells. Crude prevalence ratios (PR) and 95% confidence intervals (CI) were calculated using the log method for the intervals. Bivariate analyses were exploratory, without adjustment for multiple comparisons. The Wilson score method was used for the 95% CI for the primary prevalence. A two-tailed p-value <0.05 was considered statistically significant.

The initial binary logistic regression used forced entry of 19 parameters and is described as the full model in S1 Table. The principal model was a post hoc, exploratory modified Poisson regression with robust standard errors, selected after the initial analysis to estimate adjusted prevalence ratios (aPR) and 95% CIs directly because unintended pregnancy was common [11]. It included age (continuous, per 5 years), marital status, educational level, employment status, residence and lifetime contraceptive use (10 parameters excluding the intercept; 13 outcome events per parameter). All 350 participants had complete recorded responses for these variables. Contraceptive awareness was excluded because of discrepancies with lifetime use; partner support because the question did not establish whether participants had a partner; and the family planning decision-maker because 17 responses could not be individually allocated to the other recorded groups. Ethnicity and confidence in effective contraceptive use were not included to limit the number of parameters. Adjusted estimates describe associations conditional on the included variables and should not be interpreted as causal effects.

Sensitivity analyses were reported using Firth regression and modified Poisson regression of the full model, alternative age specifications, additional covariates, omission or substitution of the awareness item, and omission of the decision-maker variable or exclusion of the 17 unallocated records. Collinearity, sparse cells and separation were also examined. S2 Table is cited for exploratory scenarios based on hypothetical aggregate decision-maker allocations, not reconstructed participant data. Parameter counts exclude the intercept.

Ethics and confidentiality. Ethics approval was obtained from the School of Medicine Research Ethics Committee of the University of Health and Allied Sciences (protocol number UHAS-SOM REC A/122/2024-2025) and institutional permission from Ho Teaching Hospital. Written informed consent was obtained before participation; participants younger than 18 years gave assent and written consent was obtained from a parent or legal guardian. Each questionnaire was assigned a unique identifier, and access to the password-protected dataset was restricted to authorised research personnel. The authors had access to information that could identify individual participants during data collection. The study was conducted in accordance with the Declaration of Helsinki and is reported in accordance with the STROBE guideline for cross-sectional studies (S1 Checklist).

## Results

All 350 enrolled participants completed the questionnaire (100% completion, with no missing responses on the analysed variables), and the response rate among women approached was 95.1% (350 of 368). The mean age was 27.9 ± 5.9 years. Women aged 25–29 years were most represented (32.6%), followed by those aged 30–34 years (24.3%) and 20–24 years (20.3%). Most participants were married (59.7%), had completed at least secondary education (76.3%), were in income-earning employment (54.9%), and resided in Ho (70.3%). The predominant ethnic group was Ewe (65.7%). Full socio-demographic data are presented in Table 1.

**Table 1.** Demographic Profile of Respondents (N=350)

| **Characteristic** | **Category** | **Frequency (n)** | **Percentage (%)** |
|---|---|---|---|
| **Age group (years)** | 15–19 | 30 | 8.6 |
|  | 20–24 | 71 | 20.3 |
|  | 25–29 | 114 | 32.6 |
|  | 30–34 | 85 | 24.3 |
|  | ≥35 | 50 | 14.3 |
| **Marital status** | Married | 209 | 59.7 |
|  | Single | 118 | 33.7 |
|  | Divorced/Separated | 19 | 5.4 |
|  | Widowed | 4 | 1.1 |
| **Highest level of education attained** | No formal education | 14 | 4.0 |
|  | Primary | 69 | 19.7 |
|  | Secondary | 156 | 44.6 |
|  | Tertiary | 111 | 31.7 |
| **Employment status** | In income-earning employment | 192 | 54.9 |
|  | Not in income-earning employment | 158 | 45.1 |
| **Residence** | Ho | 246 | 70.3 |
|  | Outside Ho | 104 | 29.7 |
| **Ethnicity** | Ewe | 230 | 65.7 |
|  | Akan | 50 | 14.3 |
|  | Ga-Adangbe | 30 | 8.6 |
|  | Guan | 14 | 4.0 |
|  | Other | 26 | 7.4 |

**Table 2.** Reproductive health profile and contraceptive awareness (N=350)

| **Variable** | **Category** | **n** | **%** | **Mean** |
|---|---|---|---|---|
| **Current pregnancy intended** | Yes | 220 | 62.9 | N/A |
|  | No | 130 | 37.1 |  |
| **Age at first pregnancy** | <18 years | 64 | 18.3 | 20.2 years |
|  | 18–24 years | 261 | 74.6 |  |
|  | ≥25 years | 25 | 7.1 |  |
| **Self-reported number of pregnancies (inclusion of current pregnancy uncertain)** | 1 | 152 | 43.4 | 2.1 |
|  | 2–3 | 146 | 41.7 |  |
|  | 4+ | 52 | 14.9 |  |
| **Number of living children** | 0 | 36 | 10.3 | 1.7 |
|  | 1–2 | 236 | 67.4 |  |
|  | 3+ | 78 | 22.3 |  |
| **Aware of any contraceptive method** | Yes | 300 | 85.7 | N/A |
|  | No | 50 | 14.3 |  |
| **Composite awareness/prior-use measures** | Awareness or a specific named prior method | 321 | 91.7 | N/A |
|  | Awareness or any prior use | 322 | 92.0 |  |
| **Known contraceptive methods (multiple responses)** | Condoms (Male/Female) | 198 | 56.6 | N/A |
|  | Injectables | 168 | 48.0 |  |
|  | Oral Pills | 190 | 54.3 |  |
|  | Implants | 173 | 49.4 |  |
|  | Emergency contraception | 147 | 42.0 |  |
|  | IUD | 157 | 44.9 |  |
|  | Natural Methods | 128 | 36.6 |  |
|  | Other | 45 | 12.9 |  |
| **Confidence in knowledge of effective use** | Very confident | 79 | 22.6 | N/A |
|  | Somewhat confident | 141 | 40.3 |  |
|  | Neutral | 71 | 20.3 |  |
|  | Not very confident | 41 | 11.7 |  |
|  | Not at all confident | 18 | 5.1 |  |
| **Main family planning decision-maker** | Joint decision | 200 | 57.1 | N/A |
|  | Participant alone | 72 | 20.6 |  |
|  | Partner alone | 61 | 17.4 |  |
|  | Other/unallocated | 17 | 4.9 |  |

*Percentages for multiple-response items need not sum to 100%. The Other/unallocated decision-maker group is not interpretable as a distinct decision-making category.*

Awareness of at least one contraceptive method was reported by 300 participants (85.7%). The most widely recognised methods (percentages of all 350 respondents) were condoms (56.6%), oral contraceptive pills (54.3%), implants (49.4%), injectables (48.0%), intrauterine devices (44.9%) and emergency contraception (42.0%). Natural or fertility-awareness methods were reported by 36.6%. Awareness was asked as “Are you aware of any contraceptive methods?” (yes/no) and lifetime use separately. Of the 50 women who reported no awareness of any method, 22 nevertheless reported prior use; 21 identified at least one specific method and one selected an unspecified method. Original responses were retained. The composite measures classified 321 (91.7%) as aware or having used a named method and 322 (92.0%) as aware or having reported any prior use. In all, 62.9% described themselves as very or somewhat confident about using contraception effectively (Table 2).

Of 350 participants, 232 (66.3%) reported ever using a contraceptive method. Among these ever-users (n=232), the most frequently reported methods were condoms (44.0%), oral pills (40.9%), injectables (30.6%) and implants (27.6%). Participants could report more than one method (Table 3). Thirteen ever-users (5.6%) selected “Other”.

**Table 3.** Contraceptive practices, reported concerns and perceived service barriers among respondents.

| **Variable** | **Category** | **n** | **%** |
|---|---|---|---|
| **Ever used a contraceptive method** | Yes | 232 | 66.3 |
|  | No | 118 | 33.7 |
| **Contraceptive methods ever used (n=232)** | Condoms | 102 | 44.0 |
|  | Oral pills | 95 | 40.9 |
|  | Injectables | 71 | 30.6 |
|  | Implants | 64 | 27.6 |
|  | Emergency contraception | 52 | 22.4 |
|  | Natural methods | 35 | 15.1 |
|  | IUDs | 24 | 10.3 |
|  | Other | 13 | 5.6 |
| **Reasons for never use (n=118; multiple responses)** | Fear of side effects | 44 | 37.3 |
|  | Cultural/religious beliefs | 38 | 32.2 |
|  | Lack of information | 33 | 28.0 |
|  | Partner opposition | 17 | 14.4 |
|  | Not available | 13 | 11.0 |
|  | Other | 19 | 16.1 |
| **Perceived side effects (n=350; multiple responses)** | Infertility | 203 | 58.0 |
|  | Weight gain | 207 | 59.1 |
|  | Abnormal vaginal bleeding | 200 | 57.1 |
|  | Cancer | 114 | 32.6 |
|  | Loss of libido | 114 | 32.6 |
|  | Hypertension | 131 | 37.4 |
|  | Depression | 96 | 27.4 |
|  | Obesity | 102 | 29.1 |
|  | Other | 50 | 14.3 |
| **Perceived service barriers (n=350; multiple responses)** | Long waiting times | 168 | 48.0 |
|  | Cost of services | 126 | 36.0 |
|  | Judgemental provider attitudes | 113 | 32.3 |
|  | Distance to facility | 98 | 28.0 |
|  | Limited availability of preferred contraceptives | 92 | 26.3 |
|  | Fear of confidentiality breaches | 56 | 16.0 |
|  | Other | 28 | 8.0 |

*Percentages for multiple-response items need not sum to 100%.*

Among 118 participants (33.7%) who had never used a contraceptive method, 37.3% reported fear of side effects, 32.2% cultural or religious beliefs, 28.0% lack of information, 14.4% partner opposition, 11.0% method unavailability and 16.1% other reasons. More than one reason could be selected (Table 3).

Among all 350 participants, long waiting times (48.0%), cost of services (36.0%) and judgemental provider attitudes (32.3%) were the most frequently reported perceived health-service barriers to family planning. Other reported barriers were distance to the facility (28.0%), limited availability of preferred contraceptives (26.3%), fear of confidentiality breaches (16.0%) and other barriers (8.0%). Reported concerns about possible contraceptive side effects included weight gain (59.1%), infertility (58.0%), abnormal vaginal bleeding (57.1%), hypertension (37.4%), cancer (32.6%), loss of libido (32.6%), obesity (29.1%) and depression (27.4%) (Table 3). These responses describe participants’ perceptions rather than established adverse effects.

Table 4 presents participant characteristics by pregnancy intention with crude prevalence ratios. Unintended pregnancy was more frequent among single women (60.2%; crude PR 2.73, 95% CI 2.04–3.67) and divorced or separated women (63.2%; PR 2.87, 95% CI 1.87–4.40) than among married women (22.0%; Monte Carlo p<0.001), and differed by age group (χ²=10.20, df=4, p=0.037), with the highest proportion among women aged 20–24 years (52.1%; PR 1.56 relative to women aged 25–29 years, 95% CI 1.11–2.20). Women who had never used contraception more often reported unintended pregnancy than ever-users (45.8% vs 32.8%; PR 1.40, 95% CI 1.07–1.83; p=0.017). Education, employment, residence, ethnicity (χ²=6.02, df=4, p=0.198), self-reported contraceptive awareness, confidence in effective use, partner support and the main family planning decision-maker were not significantly associated with pregnancy intention in bivariate analysis.

**Table 4.** Participant characteristics by pregnancy intention, with crude prevalence ratios.

| **Characteristic** | **Total n** | **Intended n (%)** | **Unintended n (%)** | **Crude PR (95% CI)** | **p** |
|---|---|---|---|---|---|
| All participants | 350 | 220 (62.9) | 130 (37.1) |  |  |
| **Age group (years)** |  |  |  |  | **0.037** |
| 15–19 | 30 | 19 (63.3) | 11 (36.7) | 1.10 (0.64–1.88) |  |
| 20–24 | 71 | 34 (47.9) | 37 (52.1) | 1.56 (1.11–2.20) |  |
| 25–29 (ref) | 114 | 76 (66.7) | 38 (33.3) | 1.00 |  |
| 30–34 | 85 | 54 (63.5) | 31 (36.5) | 1.09 (0.75–1.60) |  |
| ≥35 | 50 | 37 (74.0) | 13 (26.0) | 0.78 (0.46–1.33) |  |
| **Marital status** |  |  |  |  | **<0.001†** |
| Married (ref) | 209 | 163 (78.0) | 46 (22.0) | 1.00 |  |
| Single | 118 | 47 (39.8) | 71 (60.2) | 2.73 (2.04–3.67) |  |
| Divorced/Separated | 19 | 7 (36.8) | 12 (63.2) | 2.87 (1.87–4.40) |  |
| Widowed | 4 | 3 (75.0) | 1 (25.0) | 1.14 (0.20–6.32) |  |
| **Education** |  |  |  |  | **0.511** |
| No formal education | 14 | 9 (64.3) | 5 (35.7) | 1.04 (0.49–2.21) |  |
| Primary | 69 | 38 (55.1) | 31 (44.9) | 1.31 (0.91–1.89) |  |
| Secondary | 156 | 100 (64.1) | 56 (35.9) | 1.05 (0.75–1.46) |  |
| Tertiary (ref) | 111 | 73 (65.8) | 38 (34.2) | 1.00 |  |
| **Employment** |  |  |  |  | **0.104** |
| In income-earning employment (ref) | 192 | 128 (66.7) | 64 (33.3) | 1.00 |  |
| Not in income-earning employment | 158 | 92 (58.2) | 66 (41.8) | 1.25 (0.95–1.64) |  |
| **Residence** |  |  |  |  | **0.414** |
| Ho (ref) | 246 | 158 (64.2) | 88 (35.8) | 1.00 |  |
| Outside Ho | 104 | 62 (59.6) | 42 (40.4) | 1.13 (0.85–1.50) |  |
| **Ethnicity** |  |  |  |  | **0.198** |
| Ewe (ref) | 230 | 154 (67.0) | 76 (33.0) | 1.00 |  |
| Akan | 50 | 29 (58.0) | 21 (42.0) | 1.27 (0.87–1.85) |  |
| Ga-Adangbe | 30 | 14 (46.7) | 16 (53.3) | 1.61 (1.10–2.36) |  |
| Guan | 14 | 8 (57.1) | 6 (42.9) | 1.30 (0.69–2.44) |  |
| Other | 26 | 15 (57.7) | 11 (42.3) | 1.28 (0.79–2.08) |  |
| **Aware of any contraceptive method** |  |  |  |  | **0.162** |
| Yes (ref) | 300 | 193 (64.3) | 107 (35.7) | 1.00 |  |
| No | 50 | 27 (54.0) | 23 (46.0) | 1.29 (0.92–1.81) |  |
| **Ever used contraception** |  |  |  |  | **0.017** |
| Yes (ref) | 232 | 156 (67.2) | 76 (32.8) | 1.00 |  |
| No | 118 | 64 (54.2) | 54 (45.8) | 1.40 (1.07–1.83) |  |
| **Confidence in effective use** |  |  |  |  | **0.292** |
| Very confident (ref) | 79 | 53 (67.1) | 26 (32.9) | 1.00 |  |
| Somewhat confident | 141 | 79 (56.0) | 62 (44.0) | 1.34 (0.93–1.93) |  |
| Neutral | 71 | 47 (66.2) | 24 (33.8) | 1.03 (0.65–1.62) |  |
| Not very confident | 41 | 28 (68.3) | 13 (31.7) | 0.96 (0.56–1.67) |  |
| Not at all confident | 18 | 13 (72.2) | 5 (27.8) | 0.84 (0.38–1.89) |  |
| **Partner support for family planning** |  |  |  |  | **0.541** |
| Yes (ref) | 166 | 109 (65.7) | 57 (34.3) | 1.00 |  |
| Not sure | 100 | 59 (59.0) | 41 (41.0) | 1.19 (0.87–1.64) |  |
| No | 84 | 52 (61.9) | 32 (38.1) | 1.11 (0.79–1.57) |  |
| **Main family planning decision-maker** |  |  |  |  | **0.171** |
| Joint decision (ref) | 200 | 118 (59.0) | 82 (41.0) | 1.00 |  |
| Participant alone | 72 | 46 (63.9) | 26 (36.1) | 0.88 (0.62–1.25) |  |
| Partner alone | 61 | 42 (68.9) | 19 (31.1) | 0.76 (0.50–1.14) |  |
| Other/unallocated | 17 | 14 (82.4) | 3 (17.6) | 0.43 (0.15–1.22) |  |

Row percentages. Ref = reference category (PR 1.00). PR = crude prevalence ratio of unintended pregnancy relative to the reference category; CI = confidence interval (log method). p = Pearson chi-square test for the variable as a whole. † Monte Carlo permutation test (expected counts <5 in some cells). Ethnicity “Other” combines six small groups. The Other/unallocated decision-maker category (n=17) retains the original recorded responses; its PR is not interpretable as a distinct decision-making category.

The principal multivariable model (modified Poisson regression; Table 5) included 350 participants, 130 outcome events and 10 parameters (13 events per parameter). The initial 19-parameter logistic model and subsequent sensitivity models are described in S1 Table.

**Table 5.** Principal exploratory multivariable analysis: modified Poisson regression (adjusted prevalence ratios)

| **Variable** | **aPR** | **95% CI** | **p** |
|---|---|---|---|
| **Age** |  |  |  |
| Per 5-year increase (continuous) | 0.89 | 0.80–1.00 | 0.047 |
| **Marital status (ref: Married)** |  |  |  |
| Single | 2.78 | 2.07–3.73 | <0.001 |
| Divorced/Separated | 2.88 | 1.79–4.64 | <0.001 |
| Widowed | 0.75 | 0.16–3.58 | 0.720 |
| **Educational level (ref: Tertiary)** |  |  |  |
| No formal education | 1.47 | 0.78–2.77 | 0.235 |
| Primary | 1.20 | 0.85–1.71 | 0.293 |
| Secondary | 0.92 | 0.68–1.25 | 0.598 |
| **Employment (ref: income-earning employment)** |  |  |  |
| Not in income-earning employment | 1.28 | 0.99–1.65 | 0.055 |
| **Residence (ref: Ho)** |  |  |  |
| Outside Ho | 1.07 | 0.82–1.40 | 0.627 |
| **Ever use of contraception (ref: Ever used)** |  |  |  |
| Never used contraception | 1.17 | 0.91–1.50 | 0.232 |

*aPR = adjusted prevalence ratio from the post hoc exploratory modified Poisson regression with robust standard errors (N=350; 130 unintended pregnancies; 10 parameters excluding the intercept, 13 events per parameter; no missing data); CI = confidence interval. Age was entered as a continuous variable (per 5-year increase). Reference categories: married; tertiary education; in income-earning employment; Ho; ever used contraception. Contraceptive awareness, partner support and the family planning decision-maker were excluded from this model.*

Unintended pregnancy was reported by 71 of 118 single women (60.2%; 95% CI 51.2–68.5), 12 of 19 divorced or separated women (63.2%; 95% CI 41.0–80.9) and 46 of 209 married women (22.0%; 95% CI 16.9–28.1). In the principal model, the prevalence of reported unintended pregnancy was higher among single women (aPR 2.78, 95% CI 2.07–3.73, p<0.001) and divorced or separated women (aPR 2.88, 95% CI 1.79–4.64, p<0.001) than among married women. Each 5-year increase in age was associated with a lower prevalence (aPR 0.89, 95% CI 0.80–1.00, p=0.047); the estimate was close to the null and the age association was not statistically significant in the full modified Poisson model with continuous age (aPR 0.90, 95% CI 0.80–1.01). Education, employment, residence and lifetime contraceptive use were not statistically significant in the principal model.

The recorded decision-maker groups comprised 200 joint decisions (57.1%), 72 participant alone (20.6%), 61 partner alone (17.4%) and 17 Other/unallocated (4.9%) (Tables 2 and 4). The last group is not interpretable as a distinct decision-making category.

The reported sensitivity analyses, including Firth regression, alternative modified Poisson models, composite awareness indicators and omission or exclusion of decision-maker records, yielded similar marital-status associations; neither composite awareness indicator was statistically significant in the corresponding adjusted model. Age-band associations were also not robust across model specifications. The reported diagnostics indicated no evidence of separation and no variance inflation factor above 1.5. S1 Table is cited for the sensitivity-model estimates.

## Discussion

In this hospital-based sample, 37.1% of pregnant women reported that their current pregnancy was unintended. This proportion is broadly comparable with some published estimates for sub-Saharan African populations, although differences in study population and the measurement of pregnancy intention limit direct comparison [2, 3]. For example, an analysis of the 2022 Ghana Demographic and Health Survey estimated the national prevalence of unintended pregnancy at 38.9% (95% CI 37.0–40.8) [10], whereas an analysis of the 2017 Ghana Maternal Health Survey among sexually active women reported 57.9% [12]; these populations and definitions differ from the present facility-based sample. The estimate applies to women recruited at Ho Teaching Hospital rather than all pregnancies in Ho Municipality or the Volta Region.

Contraceptive awareness was reported by 85.7% of participants, while 66.3% reported ever using contraception. Awareness and lifetime experience are not measures of correct, consistent use before the index pregnancy. The discrepancy between awareness and ever-use may reflect differing interpretations of contraceptive terminology, familiarity with individual methods, or recording errors; the available records cannot distinguish these explanations. Among never-users, fear of side effects was the most frequently reported reason for non-use. Concerns about infertility, abnormal bleeding and weight gain were also common in the whole sample, providing an opportunity for individualised counselling during antenatal and postpartum care, including explanation of method-specific effects separately from misconceptions about permanent infertility. The absence of information on contraceptive use immediately before conception limits interpretation of the relationship between contraceptive practices and pregnancy intention. Similar contraceptive concerns have been described in Ghanaian and other African settings [6, 13]. These perceptions indicate counselling topics to explore.

In the principal exploratory model, single and divorced or separated participants had a higher prevalence of reported unintended pregnancy than married participants. The association was similar in the reported sensitivity analyses, whereas the age association was not consistent across specifications. Published studies have also reported associations between marital status and pregnancy intention [2]. Differences in reproductive preferences, relationship circumstances, contraceptive negotiation and access to confidential family planning services may contribute, but these mechanisms were not directly assessed, and marital status should not be interpreted as a cause. Contraceptive counselling should address individual reproductive needs without making assumptions based on marital status. National survey analyses have linked women’s reproductive decision-making capacity to pregnancy intention [14]; in this sample, individual allocation of 17 decision-maker responses could not be recovered. The decision-maker findings cannot establish how specific decision-making arrangements relate to pregnancy intention.

Cultural or religious beliefs and partner opposition were among the reasons reported for never using contraception. These findings are consistent with literature describing the role of partners and social norms in contraceptive decision-making [15, 16]. Because reasons were recorded retrospectively and were not linked prospectively to contraceptive decisions, they should be interpreted as reported experiences rather than independent determinants of the current pregnancy.

Nearly half of respondents reported long waiting times (48.0%), and about one-third reported cost (36.0%) and judgemental provider attitudes (32.3%), as perceived barriers to family planning services. Similar barriers have been described for maternal care in African settings [17]. These responses may inform local service assessment, including privacy, respectful counselling and waiting-time management. However, the questionnaire did not observe service delivery or establish whether these experiences preceded the index pregnancy, so the findings do not show that service barriers caused non-use or unintended pregnancy. Possible service responses suggested by these findings, none of which was tested here, include method-specific counselling about expected effects and alternatives, explanation of return to fertility after discontinuation, voluntary partner-inclusive counselling where acceptable and safe, review of confidentiality and respectful, non-judgemental care (particularly for unmarried women), audit of waiting times, and review of the affordability of consultations and methods.

Limitations. The study recruited participants at one tertiary hospital, limiting generalisability to women attending other services and those not receiving hospital care. The cross-sectional design does not establish temporal or causal relationships. Pregnancy planning was assessed retrospectively using a single question rather than a validated multidimensional intention scale. Contraceptive ever-use did not identify consistent use immediately before the current pregnancy. Face-to-face interviews may have introduced social desirability bias, and retrospective reports of service experiences may be affected by recall. Convenience sampling in the antenatal unit and inpatient wards may have introduced selection bias, and women admitted to the wards may differ from clinic attendees, for example in the likelihood of complications. The sample comprised ongoing pregnancies receiving hospital care, so pregnancies that had ended before recruitment are not represented.

Some subgroups were small (for example, four widowed women and the 17 women in the Other/unallocated decision-maker group), giving imprecise estimates. The principal model had 13 outcome events per parameter and the full model about 6.8. The principal adjustment set was selected post hoc and residual confounding remains possible. The available analysis documentation does not specify the Python version, packages, robust covariance estimator, Firth implementation or Monte Carlo settings, which limits independent reproduction of the reported estimates and tests.

Partner-related and service-barrier variables were measured at interview and may not reflect circumstances at conception; partner support was also asked of unmarried women, with no “no partner” option. The item on the total number of pregnancies did not specify whether the current pregnancy was counted, so it cannot be interpreted as gravidity. Women who declined (18 of 368 approached, 4.9%) were not characterised, so non-response bias cannot be excluded. Twenty-two of the 50 women reporting no contraceptive awareness also reported ever using a method, suggesting possible information bias. Composite indicators were examined as sensitivity measures, not treated as validated corrections. The source of the detailed aggregate clarifications of “Other” responses was not documented, and individual decision-maker allocations were unavailable; the original categories were therefore retained. Residence measures location rather than urbanisation. Recruitment setting was not recorded for individual participants in the dataset, so differences between the antenatal unit and inpatient wards could not be assessed. Perceived service barriers were reported in general and are not attributed to Ho Teaching Hospital specifically.

## Conclusions

More than one-third of pregnant women surveyed at Ho Teaching Hospital reported that their current pregnancy was unintended. Although contraceptive awareness was high, concerns about side effects and perceived barriers to family planning services were common. Marital status at interview was associated with reported pregnancy intention in the exploratory adjusted analysis. These findings identify opportunities to improve individualised contraceptive counselling, respectful care and access to family planning within maternity services. Further investigation is needed to establish how these factors relate to contraceptive practices before conception.

## Data Availability

All data underlying the findings of this study are provided in the Supporting Information files accompanying the manuscript. The participant-level dataset is provided as S1 Data, and the corresponding data dictionary is provided as S2 Data.

## Acknowledgments

The authors thank the clinical staff of the antenatal unit and wards at Ho Teaching Hospital for facilitating data collection, and all participants who generously volunteered their time.

## Supporting information

S1 File. Study questionnaire. Interviewer-administered structured questionnaire used for data collection.

**S1 Table.** Regression sensitivity analyses. Outcome: unintended pregnancy (130/350). Modified Poisson models use HC0 robust standard errors; logistic models use model-based Wald intervals. Firth penalised logistic estimates use adjusted-score iteration and Wald intervals. All models are exploratory; original responses were preserved. Reference categories: married, tertiary education, income-earning employment, Ho, ever-use Yes, awareness measure Yes, partner support Yes, joint decision, Ewe, very confident, and age 25-29 for categorical-age models. Continuous age is scaled per five years. No individual allocation of the 17 Other records was assumed. In the expanded model, ethnicity was grouped into five categories and confidence entered with five levels. The additional parameters explain the slight difference from earlier expanded-model estimates.

| **Specification** | **N** | **Events** | **Measure** | **Single (95% CI)** | **Divorced/separated (95% CI)** |
|---|---|---|---|---|---|
| **Principal modified Poisson** | 350 | 130 | aPR | 2.78 (2.07–3.73) | 2.88 (1.79–4.64) |
| **Principal logistic** | 350 | 130 | aOR | 5.88 (3.50–9.88) | 6.77 (2.39–19.21) |
| **Full original modified Poisson** | 350 | 130 | aPR | 2.81 (2.08–3.78) | 2.85 (1.75–4.65) |
| **Full original logistic** | 350 | 130 | aOR | 6.46 (3.69–11.30) | 7.46 (2.49–22.31) |
| **Full continuous-age Poisson** | 350 | 130 | aPR | 2.88 (2.14–3.88) | 2.93 (1.80–4.76) |
| **Full continuous-age logistic** | 350 | 130 | aOR | 6.69 (3.85–11.64) | 7.54 (2.57–22.17) |
| **Full plus ethnicity and confidence** | 350 | 130 | aPR | 2.76 (2.05–3.73) | 2.71 (1.57–4.66) |
| **Full without awareness** | 350 | 130 | aPR | 2.82 (2.10–3.79) | 2.85 (1.75–4.65) |
| **Full: awareness or named prior method** | 350 | 130 | aPR | 2.80 (2.07–3.78) | 2.87 (1.76–4.68) |
| **Full: awareness or any prior use** | 350 | 130 | aPR | 2.79 (2.07–3.77) | 2.88 (1.76–4.70) |
| **Full without decision-maker** | 350 | 130 | aPR | 2.80 (2.07–3.79) | 2.82 (1.74–4.58) |
| **Full: decision-maker complete cases** | 333 | 127 | aPR | 2.75 (2.04–3.71) | 2.80 (1.72–4.54) |
| **Full Firth logistic** | 350 | 130 | aOR | 5.78 (3.34–10.02) | 6.52 (2.22–19.16) |
| Principal modified Poisson |  |  |  |  |  |
| N=350; events=130; 10 parameters excluding intercept. |  |  |  |  |  |
| **Variable** | **aPR** | **95% CI** | **p** |  |  |
| **Age (per 5 years)** | 0.89 | 0.80–1.00 | 0.047 |  |  |
| **Single** | 2.78 | 2.07–3.73 | <0.001 |  |  |
| **Divorced/Separated** | 2.88 | 1.79–4.64 | <0.001 |  |  |
| **Widowed** | 0.75 | 0.16–3.58 | 0.720 |  |  |
| **No formal education** | 1.47 | 0.78–2.77 | 0.235 |  |  |
| **Primary education** | 1.20 | 0.85–1.71 | 0.293 |  |  |
| **Secondary education** | 0.92 | 0.68–1.25 | 0.598 |  |  |
| **Not in income-earning employment** | 1.28 | 0.99–1.65 | 0.055 |  |  |
| **Outside Ho** | 1.07 | 0.82–1.40 | 0.627 |  |  |
| **Never used contraception** | 1.17 | 0.91–1.50 | 0.232 |  |  |
| Principal logistic |  |  |  |  |  |
| N=350; events=130; 10 parameters excluding intercept. |  |  |  |  |  |
| **Variable** | **aOR** | **95% CI** | **p** |  |  |
| **Age (per 5 years)** | 0.80 | 0.65–0.99 | 0.041 |  |  |
| **Single** | 5.88 | 3.50–9.88 | <0.001 |  |  |
| **Divorced/Separated** | 6.77 | 2.39–19.21 | <0.001 |  |  |
| **Widowed** | 0.55 | 0.05–6.08 | 0.622 |  |  |
| **No formal education** | 1.95 | 0.55–6.91 | 0.299 |  |  |
| **Primary education** | 1.48 | 0.74–2.94 | 0.264 |  |  |
| **Secondary education** | 0.85 | 0.48–1.51 | 0.578 |  |  |
| **Not in income-earning employment** | 1.55 | 0.95–2.54 | 0.082 |  |  |
| **Outside Ho** | 1.11 | 0.66–1.87 | 0.695 |  |  |
| **Never used contraception** | 1.34 | 0.81–2.23 | 0.258 |  |  |
| Full original modified Poisson |  |  |  |  |  |
| N=350; events=130; 19 parameters excluding intercept. |  |  |  |  |  |
| **Variable** | **aPR** | **95% CI** | **p** |  |  |
| **Age 15–19** | 1.05 | 0.60–1.83 | 0.861 |  |  |
| **Age 20–24** | 1.34 | 0.95–1.87 | 0.094 |  |  |
| **Age 30–34** | 0.99 | 0.71–1.39 | 0.965 |  |  |
| **Age ≥35** | 0.74 | 0.44–1.25 | 0.266 |  |  |
| **Single** | 2.81 | 2.08–3.78 | <0.001 |  |  |
| **Divorced/Separated** | 2.85 | 1.75–4.65 | <0.001 |  |  |
| **Widowed** | 0.75 | 0.18–3.17 | 0.697 |  |  |
| **No formal education** | 1.36 | 0.70–2.65 | 0.368 |  |  |
| **Primary education** | 1.21 | 0.84–1.74 | 0.299 |  |  |
| **Secondary education** | 0.93 | 0.69–1.27 | 0.659 |  |  |
| **Not in income-earning employment** | 1.24 | 0.96–1.60 | 0.098 |  |  |
| **Outside Ho** | 1.09 | 0.83–1.43 | 0.541 |  |  |
| **Never used contraception** | 1.14 | 0.88–1.48 | 0.318 |  |  |
| **Awareness measure (No)** | 1.06 | 0.76–1.48 | 0.726 |  |  |
| **Partner support: No** | 0.93 | 0.66–1.29 | 0.648 |  |  |
| **Partner support: Not sure** | 0.89 | 0.66–1.20 | 0.446 |  |  |
| **Decision: I make the decision alone** | 0.93 | 0.67–1.30 | 0.689 |  |  |
| **Decision: My partner makes the decision alone** | 0.83 | 0.56–1.22 | 0.337 |  |  |
| **Decision: Other** | 0.39 | 0.15–0.99 | 0.048 |  |  |
| Full original logistic |  |  |  |  |  |
| N=350; events=130; 19 parameters excluding intercept. |  |  |  |  |  |
| **Variable** | **aOR** | **95% CI** | **p** |  |  |
| **Age 15–19** | 1.14 | 0.43–3.03 | 0.800 |  |  |
| **Age 20–24** | 2.02 | 1.00–4.06 | 0.050 |  |  |
| **Age 30–34** | 1.00 | 0.51–1.98 | 0.995 |  |  |
| **Age ≥35** | 0.62 | 0.26–1.44 | 0.261 |  |  |
| **Single** | 6.46 | 3.69–11.30 | <0.001 |  |  |
| **Divorced/Separated** | 7.46 | 2.49–22.31 | <0.001 |  |  |
| **Widowed** | 0.52 | 0.04–6.04 | 0.598 |  |  |
| **No formal education** | 1.76 | 0.47–6.58 | 0.400 |  |  |
| **Primary education** | 1.45 | 0.71–2.95 | 0.303 |  |  |
| **Secondary education** | 0.85 | 0.46–1.54 | 0.585 |  |  |
| **Not in income-earning employment** | 1.49 | 0.90–2.48 | 0.122 |  |  |
| **Outside Ho** | 1.14 | 0.66–1.97 | 0.628 |  |  |
| **Never used contraception** | 1.32 | 0.77–2.27 | 0.316 |  |  |
| **Awareness measure (No)** | 1.24 | 0.60–2.57 | 0.557 |  |  |
| **Partner support: No** | 0.83 | 0.44–1.58 | 0.575 |  |  |
| **Partner support: Not sure** | 0.75 | 0.40–1.41 | 0.370 |  |  |
| **Decision: I make the decision alone** | 0.86 | 0.45–1.65 | 0.648 |  |  |
| **Decision: My partner makes the decision alone** | 0.65 | 0.32–1.32 | 0.229 |  |  |
| **Decision: Other** | 0.19 | 0.05–0.79 | 0.022 |  |  |
| Full continuous-age Poisson |  |  |  |  |  |
| N=350; events=130; 16 parameters excluding intercept. |  |  |  |  |  |
| **Variable** | **aPR** | **95% CI** | **p** |  |  |
| **Age (per 5 years)** | 0.90 | 0.80–1.01 | 0.063 |  |  |
| **Single** | 2.88 | 2.14–3.88 | <0.001 |  |  |
| **Divorced/Separated** | 2.93 | 1.80–4.76 | <0.001 |  |  |
| **Widowed** | 0.75 | 0.16–3.55 | 0.719 |  |  |
| **No formal education** | 1.35 | 0.70–2.59 | 0.370 |  |  |
| **Primary education** | 1.17 | 0.82–1.67 | 0.380 |  |  |
| **Secondary education** | 0.91 | 0.67–1.23 | 0.544 |  |  |
| **Not in income-earning employment** | 1.26 | 0.97–1.63 | 0.078 |  |  |
| **Outside Ho** | 1.06 | 0.81–1.39 | 0.679 |  |  |
| **Never used contraception** | 1.16 | 0.89–1.51 | 0.263 |  |  |
| **Awareness measure (No)** | 1.07 | 0.76–1.50 | 0.704 |  |  |
| **Partner support: No** | 0.92 | 0.66–1.29 | 0.636 |  |  |
| **Partner support: Not sure** | 0.89 | 0.66–1.21 | 0.464 |  |  |
| **Decision: I make the decision alone** | 0.92 | 0.66–1.29 | 0.621 |  |  |
| **Decision: My partner makes the decision alone** | 0.84 | 0.57–1.23 | 0.372 |  |  |
| **Decision: Other** | 0.40 | 0.16–0.99 | 0.049 |  |  |
| Full continuous-age logistic |  |  |  |  |  |
| N=350; events=130; 16 parameters excluding intercept. |  |  |  |  |  |
| **Variable** | **aOR** | **95% CI** | **p** |  |  |
| **Age (per 5 years)** | 0.81 | 0.65–1.01 | 0.058 |  |  |
| **Single** | 6.69 | 3.85–11.64 | <0.001 |  |  |
| **Divorced/Separated** | 7.54 | 2.57–22.17 | <0.001 |  |  |
| **Widowed** | 0.54 | 0.05–6.15 | 0.621 |  |  |
| **No formal education** | 1.70 | 0.47–6.22 | 0.421 |  |  |
| **Primary education** | 1.40 | 0.70–2.83 | 0.342 |  |  |
| **Secondary education** | 0.82 | 0.46–1.47 | 0.504 |  |  |
| **Not in income-earning employment** | 1.52 | 0.92–2.52 | 0.105 |  |  |
| **Outside Ho** | 1.10 | 0.64–1.89 | 0.721 |  |  |
| **Never used contraception** | 1.34 | 0.78–2.28 | 0.290 |  |  |
| **Awareness measure (No)** | 1.23 | 0.60–2.50 | 0.573 |  |  |
| **Partner support: No** | 0.85 | 0.45–1.61 | 0.622 |  |  |
| **Partner support: Not sure** | 0.76 | 0.41–1.42 | 0.394 |  |  |
| **Decision: I make the decision alone** | 0.85 | 0.44–1.63 | 0.617 |  |  |
| **Decision: My partner makes the decision alone** | 0.68 | 0.34–1.36 | 0.274 |  |  |
| **Decision: Other** | 0.21 | 0.05–0.84 | 0.028 |  |  |
| Full plus ethnicity and confidence |  |  |  |  |  |
| N=350; events=130; 27 parameters excluding intercept. |  |  |  |  |  |
| **Variable** | **aPR** | **95% CI** | **p** |  |  |
| **Age 15–19** | 1.03 | 0.59–1.80 | 0.913 |  |  |
| **Age 20–24** | 1.35 | 0.95–1.91 | 0.097 |  |  |
| **Age 30–34** | 0.98 | 0.69–1.38 | 0.888 |  |  |
| **Age ≥35** | 0.76 | 0.44–1.30 | 0.315 |  |  |
| **Single** | 2.76 | 2.05–3.73 | <0.001 |  |  |
| **Divorced/Separated** | 2.71 | 1.57–4.66 | <0.001 |  |  |
| **Widowed** | 0.68 | 0.21–2.23 | 0.523 |  |  |
| **No formal education** | 1.36 | 0.70–2.66 | 0.369 |  |  |
| **Primary education** | 1.22 | 0.84–1.76 | 0.299 |  |  |
| **Secondary education** | 0.98 | 0.71–1.33 | 0.883 |  |  |
| **Not in income-earning employment** | 1.29 | 0.98–1.69 | 0.068 |  |  |
| **Outside Ho** | 1.08 | 0.82–1.43 | 0.575 |  |  |
| **Never used contraception** | 1.11 | 0.85–1.45 | 0.459 |  |  |
| **Awareness measure (No)** | 1.08 | 0.76–1.54 | 0.667 |  |  |
| **Partner support: No** | 0.91 | 0.65–1.28 | 0.597 |  |  |
| **Partner support: Not sure** | 0.87 | 0.64–1.19 | 0.394 |  |  |
| **Decision: I make the decision alone** | 0.93 | 0.66–1.31 | 0.689 |  |  |
| **Decision: My partner makes the decision alone** | 0.81 | 0.54–1.20 | 0.286 |  |  |
| **Decision: Other** | 0.42 | 0.16–1.08 | 0.073 |  |  |
| **Ethnicity: Akan** | 1.25 | 0.87–1.80 | 0.224 |  |  |
| **Ethnicity: Ga-Adangbe** | 1.50 | 1.02–2.20 | 0.040 |  |  |
| **Ethnicity: Guan** | 1.28 | 0.70–2.33 | 0.429 |  |  |
| **Ethnicity: Other** | 1.06 | 0.64–1.77 | 0.812 |  |  |
| **Confidence: Somewhat confident** | 1.15 | 0.81–1.63 | 0.427 |  |  |
| **Confidence: Neutral** | 1.06 | 0.70–1.61 | 0.793 |  |  |
| **Confidence: Not very confident** | 0.94 | 0.55–1.60 | 0.815 |  |  |
| **Confidence: Not confident at all** | 0.63 | 0.32–1.24 | 0.181 |  |  |
| Full without awareness |  |  |  |  |  |
| N=350; events=130; 18 parameters excluding intercept. |  |  |  |  |  |
| **Variable** | **aPR** | **95% CI** | **p** |  |  |
| **Age 15–19** | 1.04 | 0.60–1.81 | 0.890 |  |  |
| **Age 20–24** | 1.33 | 0.95–1.87 | 0.095 |  |  |
| **Age 30–34** | 0.99 | 0.70–1.39 | 0.939 |  |  |
| **Age ≥35** | 0.74 | 0.44–1.25 | 0.260 |  |  |
| **Single** | 2.82 | 2.10–3.79 | <0.001 |  |  |
| **Divorced/Separated** | 2.85 | 1.75–4.65 | <0.001 |  |  |
| **Widowed** | 0.74 | 0.18–3.12 | 0.683 |  |  |
| **No formal education** | 1.35 | 0.69–2.64 | 0.378 |  |  |
| **Primary education** | 1.21 | 0.85–1.74 | 0.289 |  |  |
| **Secondary education** | 0.93 | 0.69–1.27 | 0.662 |  |  |
| **Not in income-earning employment** | 1.24 | 0.96–1.61 | 0.093 |  |  |
| **Outside Ho** | 1.09 | 0.83–1.43 | 0.551 |  |  |
| **Never used contraception** | 1.15 | 0.89–1.49 | 0.273 |  |  |
| **Partner support: No** | 0.92 | 0.66–1.28 | 0.627 |  |  |
| **Partner support: Not sure** | 0.88 | 0.66–1.19 | 0.407 |  |  |
| **Decision: I make the decision alone** | 0.93 | 0.67–1.30 | 0.679 |  |  |
| **Decision: My partner makes the decision alone** | 0.82 | 0.56–1.21 | 0.323 |  |  |
| **Decision: Other** | 0.39 | 0.15–0.99 | 0.048 |  |  |
| Full: awareness or named prior method |  |  |  |  |  |
| N=350; events=130; 19 parameters excluding intercept. |  |  |  |  |  |
| **Variable** | **aPR** | **95% CI** | **p** |  |  |
| **Age 15–19** | 1.05 | 0.60–1.83 | 0.858 |  |  |
| **Age 20–24** | 1.34 | 0.96–1.88 | 0.090 |  |  |
| **Age 30–34** | 0.99 | 0.70–1.39 | 0.946 |  |  |
| **Age ≥35** | 0.74 | 0.44–1.25 | 0.263 |  |  |
| **Single** | 2.80 | 2.07–3.78 | <0.001 |  |  |
| **Divorced/Separated** | 2.87 | 1.76–4.68 | <0.001 |  |  |
| **Widowed** | 0.75 | 0.18–3.18 | 0.699 |  |  |
| **No formal education** | 1.35 | 0.70–2.63 | 0.370 |  |  |
| **Primary education** | 1.20 | 0.84–1.74 | 0.318 |  |  |
| **Secondary education** | 0.93 | 0.69–1.26 | 0.651 |  |  |
| **Not in income-earning employment** | 1.24 | 0.96–1.60 | 0.097 |  |  |
| **Outside Ho** | 1.09 | 0.83–1.43 | 0.543 |  |  |
| **Never used contraception** | 1.13 | 0.85–1.50 | 0.416 |  |  |
| **Awareness measure (No)** | 1.08 | 0.69–1.70 | 0.722 |  |  |
| **Partner support: No** | 0.93 | 0.66–1.29 | 0.647 |  |  |
| **Partner support: Not sure** | 0.89 | 0.66–1.21 | 0.460 |  |  |
| **Decision: I make the decision alone** | 0.94 | 0.67–1.32 | 0.719 |  |  |
| **Decision: My partner makes the decision alone** | 0.83 | 0.56–1.22 | 0.341 |  |  |
| **Decision: Other** | 0.39 | 0.15–0.99 | 0.049 |  |  |
| Full: awareness or any prior use |  |  |  |  |  |
| N=350; events=130; 19 parameters excluding intercept. |  |  |  |  |  |
| **Variable** | **aPR** | **95% CI** | **p** |  |  |
| **Age 15–19** | 1.06 | 0.61–1.85 | 0.833 |  |  |
| **Age 20–24** | 1.34 | 0.96–1.88 | 0.088 |  |  |
| **Age 30–34** | 0.99 | 0.71–1.39 | 0.953 |  |  |
| **Age ≥35** | 0.75 | 0.44–1.26 | 0.271 |  |  |
| **Single** | 2.79 | 2.07–3.77 | <0.001 |  |  |
| **Divorced/Separated** | 2.88 | 1.76–4.70 | <0.001 |  |  |
| **Widowed** | 0.76 | 0.18–3.24 | 0.713 |  |  |
| **No formal education** | 1.36 | 0.70–2.62 | 0.364 |  |  |
| **Primary education** | 1.20 | 0.83–1.73 | 0.324 |  |  |
| **Secondary education** | 0.93 | 0.69–1.26 | 0.641 |  |  |
| **Not in income-earning employment** | 1.24 | 0.96–1.60 | 0.098 |  |  |
| **Outside Ho** | 1.09 | 0.83–1.44 | 0.529 |  |  |
| **Never used contraception** | 1.11 | 0.83–1.48 | 0.498 |  |  |
| **Awareness measure (No)** | 1.15 | 0.73–1.81 | 0.542 |  |  |
| **Partner support: No** | 0.93 | 0.67–1.29 | 0.653 |  |  |
| **Partner support: Not sure** | 0.90 | 0.66–1.22 | 0.483 |  |  |
| **Decision: I make the decision alone** | 0.94 | 0.67–1.33 | 0.743 |  |  |
| **Decision: My partner makes the decision alone** | 0.83 | 0.56–1.24 | 0.364 |  |  |
| **Decision: Other** | 0.39 | 0.16–0.99 | 0.049 |  |  |
| Full without decision-maker |  |  |  |  |  |
| N=350; events=130; 16 parameters excluding intercept. |  |  |  |  |  |
| **Variable** | **aPR** | **95% CI** | **p** |  |  |
| **Age 15–19** | 1.07 | 0.61–1.87 | 0.814 |  |  |
| **Age 20–24** | 1.29 | 0.92–1.80 | 0.135 |  |  |
| **Age 30–34** | 0.97 | 0.69–1.36 | 0.845 |  |  |
| **Age ≥35** | 0.70 | 0.41–1.18 | 0.175 |  |  |
| **Single** | 2.80 | 2.07–3.79 | <0.001 |  |  |
| **Divorced/Separated** | 2.82 | 1.74–4.58 | <0.001 |  |  |
| **Widowed** | 0.77 | 0.18–3.23 | 0.719 |  |  |
| **No formal education** | 1.45 | 0.76–2.77 | 0.253 |  |  |
| **Primary education** | 1.23 | 0.86–1.76 | 0.260 |  |  |
| **Secondary education** | 0.94 | 0.69–1.28 | 0.713 |  |  |
| **Not in income-earning employment** | 1.27 | 0.98–1.63 | 0.069 |  |  |
| **Outside Ho** | 1.10 | 0.84–1.45 | 0.498 |  |  |
| **Never used contraception** | 1.15 | 0.88–1.49 | 0.308 |  |  |
| **Awareness measure (No)** | 1.08 | 0.78–1.49 | 0.656 |  |  |
| **Partner support: No** | 0.94 | 0.68–1.31 | 0.716 |  |  |
| **Partner support: Not sure** | 0.87 | 0.64–1.18 | 0.369 |  |  |
| Full: decision-maker complete cases |  |  |  |  |  |
| N=333; events=127; 18 parameters excluding intercept. |  |  |  |  |  |
| **Variable** | **aPR** | **95% CI** | **p** |  |  |
| **Age 15–19** | 1.08 | 0.62–1.88 | 0.786 |  |  |
| **Age 20–24** | 1.38 | 0.98–1.94 | 0.061 |  |  |
| **Age 30–34** | 1.01 | 0.72–1.42 | 0.961 |  |  |
| **Age ≥35** | 0.78 | 0.46–1.31 | 0.340 |  |  |
| **Single** | 2.75 | 2.04–3.71 | <0.001 |  |  |
| **Divorced/Separated** | 2.80 | 1.72–4.54 | <0.001 |  |  |
| **Widowed** | 0.72 | 0.17–3.06 | 0.661 |  |  |
| **No formal education** | 1.36 | 0.69–2.66 | 0.374 |  |  |
| **Primary education** | 1.21 | 0.84–1.76 | 0.307 |  |  |
| **Secondary education** | 0.97 | 0.71–1.32 | 0.853 |  |  |
| **Not in income-earning employment** | 1.26 | 0.97–1.64 | 0.079 |  |  |
| **Outside Ho** | 1.08 | 0.82–1.42 | 0.594 |  |  |
| **Never used contraception** | 1.12 | 0.86–1.46 | 0.383 |  |  |
| **Awareness measure (No)** | 1.03 | 0.73–1.46 | 0.849 |  |  |
| **Partner support: No** | 0.90 | 0.65–1.26 | 0.544 |  |  |
| **Partner support: Not sure** | 0.85 | 0.63–1.16 | 0.301 |  |  |
| **Decision: I make the decision alone** | 0.94 | 0.67–1.31 | 0.695 |  |  |
| **Decision: My partner makes the decision alone** | 0.82 | 0.55–1.20 | 0.305 |  |  |
| Full Firth logistic |  |  |  |  |  |
| N=350; events=130; 19 parameters excluding intercept. |  |  |  |  |  |
| **Variable** | **aOR** | **95% CI** | **p** |  |  |
| **Age 15–19** | 1.14 | 0.44–3.00 | 0.786 |  |  |
| **Age 20–24** | 1.93 | 0.97–3.85 | 0.061 |  |  |
| **Age 30–34** | 1.01 | 0.52–1.97 | 0.984 |  |  |
| **Age ≥35** | 0.64 | 0.28–1.47 | 0.297 |  |  |
| **Single** | 5.78 | 3.34–10.02 | <0.001 |  |  |
| **Divorced/Separated** | 6.52 | 2.22–19.16 | <0.001 |  |  |
| **Widowed** | 0.67 | 0.07–6.81 | 0.733 |  |  |
| **No formal education** | 1.74 | 0.48–6.34 | 0.404 |  |  |
| **Primary education** | 1.41 | 0.70–2.84 | 0.332 |  |  |
| **Secondary education** | 0.85 | 0.47–1.54 | 0.597 |  |  |
| **Not in income-earning employment** | 1.46 | 0.88–2.40 | 0.140 |  |  |
| **Outside Ho** | 1.14 | 0.66–1.94 | 0.641 |  |  |
| **Never used contraception** | 1.30 | 0.76–2.22 | 0.338 |  |  |
| **Awareness measure (No)** | 1.24 | 0.61–2.53 | 0.559 |  |  |
| **Partner support: No** | 0.85 | 0.45–1.59 | 0.611 |  |  |
| **Partner support: Not sure** | 0.77 | 0.41–1.44 | 0.412 |  |  |
| **Decision: I make the decision alone** | 0.87 | 0.46–1.65 | 0.663 |  |  |
| **Decision: My partner makes the decision alone** | 0.67 | 0.33–1.34 | 0.258 |  |  |
| **Decision: Other** | 0.23 | 0.06–0.89 | 0.033 |  |  |

Original full logistic model diagnostics: likelihood-ratio χ<sup>2</sup>=79.38 (19 df, p<0.001); Nagelkerke pseudo-R<sup>2</sup>=0.277. The manuscript retains the reported SPSS Hosmer–Lemeshow p=0.627; the Python equal-sized decile calculation gives χ<sup>2</sup>=6.11 (8 df, p=0.635), reflecting a slightly different grouping convention. Maximum variance inflation factor for the 19-parameter design was 1.43. The quadratic-age likelihood-ratio test p=0.712.

S2 Table. Decision-maker allocation sensitivity. Exploratory scenarios based on aggregate decision-maker allocations.

S1 Checklist. STROBE checklist for cross-sectional studies.

